# Circadian Rest–Activity Rhythms Derived from Wrist Actigraphy in Bipolar Versus Unipolar Depression: An Exploratory Estimation Study

**DOI:** 10.64898/2026.12.04.26369662

**Authors:** Efehan Yavuz

## Abstract

**Background:** Bipolar depression is frequently misdiagnosed as unipolar depression, necessitating objective markers. Actigraphy-measured rest–activity rhythms have rarely been compared directly between these groups, with inconsistent results. We estimated the magnitude and direction of these differences.

**Methods:** In a cross-sectional secondary analysis of the open Depresjon dataset, we compared 8 bipolar (7 bipolar II, 1 bipolar I) and 15 unipolar patients; 32 controls provided a descriptive reference. Recordings spanned about two weeks (valid days: ≥20 wear-hours). Under a registered analysis plan, relative amplitude (RA) was the primary measure, alongside eight exploratory measures. Differences were estimated using Welch’s mean differences (with 95% confidence intervals [CIs]), Hedges’ g, and Cliff’s δ.

**Results:** Mean RA was 0.887 ± 0.078 for bipolar and 0.940 ± 0.024 for unipolar patients. Welch mean difference was inconclusive (−0.053, 95% CI [−0.118, 0.012], p = 0.096). However, Cliff’s δ (−0.62, 95% CI [−0.87, −0.12]) was consistent with lower RA in the bipolar group. Hedges’ g spanned large to negligible effects. Because the estimators diverged, the finding was labelled “not robust (sensitive to outliers)”; the Welch estimate was influenced by a single extreme value in the bipolar group. This pattern persisted across sensitivity analyses (excluding inpatients; restricting RA to the first 12 valid days). All eight exploratory measures yielded inconclusive results.

**Conclusion:** RA may be lower in bipolar depression, but this signal is fragile and depends on the choice of estimator. These exploratory findings require confirmation in larger samples. The reported effect size estimates can inform power calculations for future studies.

## 1. Introduction

Bipolar disorder is characterized by a long-term course where depressive symptoms predominate; patients with bipolar I disorder spend most of their symptomatic time with depressive symptoms (Judd et al., 2002). Because the clinical presentations can overlap, bipolar disorder is frequently misdiagnosed as unipolar major depressive disorder. In a survey of individuals with bipolar disorder, 69% reported having been misdiagnosed, most often with unipolar depression (Hirschfeld et al., 2003). Diagnostic delay is substantial, with an average interval of 5.8 years between illness onset and targeted treatment (Dagani et al., 2017). Crucially, treating bipolar depression with antidepressant monotherapy—without a concurrent mood stabilizer—increases the risk of manic switching (Viktorin et al., 2014). Therefore, there is a critical need for objective markers that can assist clinicians in differentiating between unipolar and bipolar depressive episodes.

Actigraphy offers a non-invasive, objective method for continuously monitoring rest–activity patterns over multiple days. The resulting time-series data are frequently analyzed using non-parametric circadian rhythm variables. These include relative amplitude (RA), which quantifies the day–night contrast in activity (Van Someren et al., 1999); interdaily stability (IS) and intradaily variability (IV), which measure rhythm consistency across days and fragmentation within days, respectively (Witting et al., 1990); and M10 and L5, representing the average activity during the ten most active and five least active consecutive hours of the day. While circadian rhythm disruptions are prevalent across various mood disorders and are not strictly specific to bipolar disorder (McCarthy et al., 2022), a lower RA has been associated with both lifetime major depression and bipolar disorder in a large population-based sample (Lyall et al., 2018). This disruption in the day–night rest–activity contrast makes RA a plausible candidate measure for comparing bipolar and unipolar depression.

Despite the potential of actigraphy, studies directly comparing unipolar and bipolar depression remain limited and yield inconsistent findings. A recent meta-analysis demonstrated that overall activity levels are similarly reduced in both unipolar and bipolar depression compared to controls, suggesting that mean activity alone is not sufficiently discriminative (Wüthrich et al., 2022). Bipolar depression has been associated with higher rates of psychomotor retardation and hypersomnia than unipolar depression (Leseur et al., 2024). A meta-analysis of objective sleep markers identified only a few eligible studies, many with low statistical power (Leseur et al., 2025). Direct actigraphic comparisons reflect this inconsistency: while Leseur et al. (2026) reported lower L5 and M10 values in bipolar patients, earlier research by Krane-Gartiser et al. (2017) found no differences in overall 24-hour activity between mood disorder groups.

The open-access *Depresjon* dataset (Garcia-Ceja et al., 2018) provides a valuable resource for actigraphic research and has been widely utilized in machine learning studies aiming to distinguish depressed patients from controls (e.g., Jakobsen et al., 2020). Recently, Thelagathoti et al. (2026) calculated non-parametric measures (RA, IS, IV, M10, and L5) within this dataset, but their analysis was restricted to comparing the pooled depression group against controls, without differentiating between depression subtypes. The original investigators of the dataset, Berle et al. (2010), briefly noted no differences between the unipolar and bipolar subgroups but reported no numerical results. To our knowledge, no study has yet reported the effect sizes and confidence intervals for the differences between unipolar and bipolar depression in this dataset, nor have measures such as M10, L5, and their respective onset times been directly compared between these two clinical groups.

The present study aims to estimate the magnitude and direction of differences in circadian rest–activity rhythms between unipolar and bipolar depression using the *Depresjon* dataset. Adopting an estimation-focused approach, this study prioritizes effect sizes and confidence intervals over dichotomous significance testing. Under a registered statistical analysis plan, RA was designated as the primary outcome measure, while eight other actigraphic measures were assessed as exploratory outcomes. We hypothesized that RA would be lower in the bipolar group, because psychomotor retardation and hypersomnia are more common in bipolar depression (Leseur et al., 2024) and would be expected to lower daytime activity (M10) without a corresponding reduction in nighttime activity (L5). Given the markedly small sample size of the clinical subgroups, this study functions as an exploratory, pilot investigation; its primary goal is to provide effect size estimates with confidence intervals that can inform power calculations for future, adequately powered confirmatory studies.

## 2. Methods

### 2.1 Study design and registration

This study represents a cross-sectional secondary analysis of the openly accessible Depresjon wrist-actigraphy dataset (Garcia-Ceja et al., 2018). Our primary analytical focus was the comparison between adults experiencing a bipolar depressive episode and those in a unipolar depressive episode. Control participants were used strictly as a descriptive reference and were omitted from statistical comparisons. Methodologically, our approach was designed to estimate the magnitude and direction of group differences using confidence intervals, rather than relying on null hypothesis significance testing. The reporting of this study complies with the STROBE (Strengthening the Reporting of Observational Studies in Epidemiology; von Elm et al., 2007) guideline for cross-sectional research.

The statistical analysis plan (SAP) was retrospectively registered on the Open Science Framework (OSF) on September 20, 2026, using the OSF Preregistration template (https://doi.org/10.17605/OSF.IO/ZQPD9), and archived with the registration as SAP_v1.0.pdf. Before writing this plan, we had seen specific preprocessing outputs: Cohen’s d values for the bipolar–unipolar comparisons of RA (relative amplitude), M10 (the most active 10-hour period), L5 (the least active 5-hour period), both onset-consistency measures, IS (interdaily stability), and IV (intradaily variability)—assessed in both the full sample and the inpatient-excluded subset. However, no confidence intervals (CI), Hedges’ g, Cliff’s delta, or circular analyses of onset times had been computed. The formally registered analyses were executed a single time, approximately 15 minutes after the registration was submitted. Subsequently, on September 29, 2026, the OSF registration was amended to correct a factual inaccuracy regarding the source data and to ensure the comprehensive disclosure of prior knowledge (Section 2.8).

### 2.2 Data source and participants

This study used the openly available Depresjon dataset (Garcia-Ceja et al., 2018), which contains wrist-actigraphy recordings and clinical information for 55 adults. These data were originally collected between May 2002 and February 2006 to investigate motor activity in depression and schizophrenia (Berle et al., 2010), with mood disorder diagnoses established through semi-structured clinical interviews (SCID-I; Structured Clinical Interview for DSM-IV Axis I Disorders) according to DSM-IV (Diagnostic and Statistical Manual of Mental Disorders, Fourth Edition; American Psychiatric Association, 1994) criteria. All 55 participants were included in the analysis without participant-level exclusion criteria and were grouped by diagnosis to match our study design.

#### Patient group

The focal group for our analysis comprised 23 patients recorded during an active depressive episode. Diagnoses were coded in the source data as unipolar depression (n = 15), bipolar II disorder (n = 7), and bipolar I disorder (n = 1). For the purposes of our primary comparison between unipolar and bipolar depressive episodes, the two bipolar subtypes were aggregated into a single bipolar group (n = 8). Five patients—all within the unipolar group— were receiving inpatient care at the time of recording, while the remaining 18 were outpatients. Clinical data for this group include depression severity, assessed with the Montgomery–Åsberg Depression Rating Scale (MADRS; Montgomery and Åsberg, 1979) at both the start and end of the recordings, and the presence of melancholia, which was recorded for 20 of the 23 patients. Sex and age (in five-year bands) were recorded for all 55 participants.

#### Control group

The dataset also includes 32 control participants. According to Berle et al. (2010), 23 of them were hospital employees, five were students and four were patients attending a primary care office who had no serious symptoms, either medical or psychiatric; none of the 32 had previously experienced mood or psychotic symptoms. Consistent with our analysis plan, this control group served only as a descriptive reference and was not included in any statistical comparison.

### 2.3 Ethics

Berle et al. (2010) reported that their study protocol had received approval from the local ethics committee in Norway (REK III, Health West). The dataset does not include directly identifying information. The dataset was obtained from Zenodo (https://doi.org/10.5281/zenodo.1219550). It is available for analysis on the condition that it is used only for research and educational purposes, and the present analysis met this condition. The present study is a secondary analysis of these openly available data: no new data were collected, no participant was contacted, and no attempt was made to link the data with other sources or to identify any individual. No additional institutional ethics approval was obtained for this analysis. The participants contributed their data to the original study, and we have tried to use them with the care that this trust deserves; we state the absence of additional approval openly so that readers can judge it for themselves.

### 2.4 Actigraphy recording and preprocessing

In the original study, each participant wore an actigraph (Actiwatch, model AW4; Cambridge Neurotechnology Ltd., England) on the right wrist. The device uses a piezoelectric accelerometer that records an integrated measure of movement intensity; it samples at 32 Hz, registers movements above 0.05 g and stores an activity count for each minute (Garcia-Ceja et al., 2018). According to Berle et al. (2010), recordings were made continuously over two weeks.

Criteria for non-wear time and valid days were established for this study and prespecified in the SAP before the registered analyses were run (see Section 2.1). A minute was labelled as non-wear if either of two rules applied: Rule 1, within a 60-minute window, the standard deviation of the activity counts was below 1.0 and the mean was below 5.0; or Rule 2, the same non-zero count was repeated for at least 60 consecutive minutes, given that a wrist-worn monitor is unlikely to maintain constant non-zero counts over prolonged intervals. A day was considered valid if it was a complete 1,440-minute calendar day with at least 20 hours of wear time. For M10 and L5, the following day also had to be valid, because these windows can extend past midnight. Of the 1,144 raw calendar days, 723 were valid, and 653 of these were M10/L5 days. For IS and IV, each participant’s first 12 valid days were used; three participants (condition_8, control_1 and control_10) had fewer than 12 valid days and were excluded from these two measures only. Unlike Garcia-Ceja et al. (2018), we did not use the days column of the dataset: they analysed 693 days, whereas we used the 723 days that met our wear-time rules. All rules were implemented in a script (v6) that was frozen before the analysis plan was registered.

### 2.5 Outcome measures

M10 and L5 are the mean activity levels of the 10 most active consecutive hours and the 5 quietest consecutive hours of the day, respectively. Our primary outcome was relative amplitude (RA), which was calculated as the contrast between the two: RA = (M10 − L5)/(M10 + L5). RA approaches 1 when a person is very active during the day and very quiet at night (Van Someren et al., 1999). For each M10/L5 day, M10 and L5 were identified and the RA of that day was calculated; this was repeated for every selected day, and the mean of these daily values was then calculated. The other outcomes were exploratory: IS and IV (60-minute bins), M10, L5, L5 onset, M10 onset, and the day-to-day consistency of L5 onset and M10 onset (L5 onset R and M10 onset R).

The IS value indicates the day-to-day similarity of rest–activity levels and ranges from 0 to 1; a value close to 1 implies high day-to-day consistency (Witting et al., 1990). IV indicates how fragmented the day is; it is high when a person sleeps and wakes repeatedly throughout the day. IS and IV were calculated using 60-minute bins. Because IS depends on the number of recorded days, both were standardized to 12 days to ensure that all participants contributed an equal number of days. IV depends on bin width(Fossion et al., 2017; Gonçalves et al., 2014); in our dataset, IV increased consistently as the bin size grew from 1 to 120 minutes. IV is therefore always reported together with its bin width, and a 30-minute version of IS and IV is presented as a sensitivity analysis (Section 2.6).

L5 onset and M10 onset indicate the times at which the rest and active windows begin, that is, the timing of the rhythm. A primary issue with onset times is that clock time resets at the 24-hour mark, so an arithmetic mean calculated across this point leads to mathematically incorrect results. This issue was resolved by converting each day’s onset time into an angle on a 24-hour dial, calculating the mean sine and cosine of these daily angles, and deriving the participant’s mean onset time from these two averages (Fisher, 1993). R indicates how consistent the onset time is from day to day: 1 means the same time every day, and 0 means that the times are scattered. R was calculated from the same mean sine and cosine values. An onset time was considered not determinable under two conditions: (1) when the optimal window began at the boundary of the search interval (00:00, or 23:59 if the search could not extend into the subsequent day), and (2) when tied optimal windows spanned more than 720 minutes, precluding the identification of a unique start time. Days on which an onset could not be determined were excluded from the calculation of the participant’s mean onset and R; participants with fewer than five days with a determinable onset were excluded from the onset analysis. Each participant contributed a single value for each measure, and M10 and L5 were averaged within each participant.

### 2.6 Statistical analysis

To prioritize estimation over null-hypothesis significance testing, raw, untransformed scores were analyzed using a single representative value per participant for each measure (8 bipolar and 15 unipolar participants). The mean difference was presented with a 95% confidence interval (CI) using the Welch–Satterthwaite approach, without assuming equal variances (Welch, 1947). This was accompanied by a small-sample-corrected Hedges’ g (Hedges, 1981) effect size, with a 95% CI from the noncentral t distribution (Cumming and Finch, 2001). In addition, the outlier-robust, rank-based Cliff’s delta compared each bipolar–unipolar pair (8 × 15 = 120 pairs; Cliff, 1993).

Circular data, converted to deviations of ±12 hours from the common mean (positive values indicating a later rhythm in the bipolar group), and R values, treated as linear metrics, were analyzed using these three methods. Because deviations exceeding 6 hours invalidate linearization, a fallback method was used for onset times if any participant’s deviation exceeded 6 hours; otherwise, the three methods were used as described. In the fallback method, instead of the three methods, the difference between the circular means of the groups was reported with a 95% confidence interval calculated by percentile bootstrapping (Efron and Tibshirani, 1993; 10,000 resamples; fixed seed 20260919) and labeled as “approximate”.

To avoid compounding uncertainty in the small sample (n = 23), no covariate adjustments (e.g., for age or sex; Table 1) were applied. Because no binary significance decisions were made, multiple-comparison corrections (Holm, Bonferroni) were not applied (Bender and Lange, 2001); we note, however, that there is an approximately 34% probability that at least one of the eight secondary confidence intervals (CIs) excludes zero by chance. A Welch p-value was reported for the primary outcome (RA) only, for completeness, and the word “significant” was not used.

**Table 1.** Demographic, clinical, and actigraphic characteristics of the study sample

| **Characteristic** | **Bipolar (n = 8)** | **Unipolar (n = 15)** | **Controls (n = 32)** |
|---|---|---|---|
| **Demographics** |  |  |  |
| **Sex**, *n (%)* |  |  |  |
| Female | 3 (37.5%) | 7 (46.7%) | 20 (62.5%) |
| Male | 5 (62.5%) | 8 (53.3%) | 12 (37.5%) |
| **Age band (years)**, *n (%)* |  |  |  |
| 20–24 | 1 (12.5%) | 0 (0.0%) | 5 (15.6%) |
| 25–29 | 0 (0.0%) | 2 (13.3%) | 5 (15.6%) |
| 30–34 | 0 (0.0%) | 2 (13.3%) | 5 (15.6%) |
| 35–39 | 1 (12.5%) | 3 (20.0%) | 3 (9.4%) |
| 40–44 | 3 (37.5%) | 0 (0.0%) | 2 (6.2%) |
| 45–49 | 1 (12.5%) | 4 (26.7%) | 4 (12.5%) |
| 50–54 | 1 (12.5%) | 2 (13.3%) | 6 (18.8%) |
| 55–59 | 0 (0.0%) | 1 (6.7%) | 0 (0.0%) |
| 60–64 | 1 (12.5%) | 0 (0.0%) | 1 (3.1%) |
| 65–69 | 0 (0.0%) | 1 (6.7%) | 1 (3.1%) |
| *Median age band* | *40–44* | *45–49* | *35–39* |
| **Clinical characteristics** |  |  |  |
| **Inpatient status**, *n (%)* |  |  |  |
| Inpatient | 0 (0.0%) | 5 (33.3%) | — |
| Outpatient | 8 (100.0%) | 10 (66.7%) | — |
| **Melancholia**, *n (%)* |  |  |  |
| Yes | 0 (0.0%) | 1 (6.7%) | — |
| No | 6 (75.0%) | 13 (86.7%) | — |
| Not recorded | 2 (25.0%) | 1 (6.7%) | — |
| **MADRS score**, *mean ± SD* |  |  |  |
| At start of recording | 22.50 ± 4.21 | 22.87 ± 5.22 | — |
| At end of recording | 18.12 ± 5.54 | 21.00 ± 4.09 | — |
| **Actigraphy recording parameters**, *mean ± SD* |  |  |  |
| Valid days | 13.50 ± 1.93 | 13.20 ± 1.78 | 13.03 ± 1.66 |
| M10/L5 days | 12.50 ± 1.93 | 11.87 ± 2.17 | 11.72 ± 1.99 |

*Note.* ± = mean ± standard deviation (SD). Categorical variables are reported as frequency with percentage [*n (%)*]. Age was recorded exclusively in 5-year intervals in the primary dataset; therefore, categorical distributions and the median age band are presented. MADRS = Montgomery–Åsberg Depression Rating Scale (administered only to clinical groups). “—” = not applicable (data were not collected for the control group). No formal statistical hypothesis testing was performed between groups; values represent descriptive statistics.

Interpretations strictly avoided definitive terms (”proven”, “no difference”, “similar”). Instead, results were described as “consistent with” a difference when the 95% CI excluded zero and as “inconclusive” when it included zero. Effect magnitudes were described using both CI bounds against Cohen’s (1988) thresholds (0.2, 0.5 and 0.8).

As in the OSF registration, four sensitivity analyses prespecified in the SAP are designated as S1–S4. S1 was the analysis performed after removing the inpatients from the analysis; S2 was the IS and IV analysis conducted using 30-minute bins; S3 was the IS and IV analysis performed across all valid days; and S4 was the RA analysis performed using the first 12 valid days. Under the premise that secondary findings never supersede the primary finding, predefined rules specified that conflicting results between the estimators be flagged as “not robust/sensitive to outliers”; that, if any point estimate in the S1 sensitivity analysis shrank by more than half or reversed direction, the possibility that this reflected inpatient status be addressed in the Discussion; and that any contradiction between the reference IV_60 and IV_30(IV computed with 60-minute and 30-minute bins) be labeled “scale-dependent”.

### 2.7 Reproducibility and software

Python 3.14.6, pandas 3.0.6, NumPy 2.5.3 and SciPy 1.18.1 were used to reproduce the analysis. On October 1, 2026, the analysis was re-run with the unchanged script, and the results were identical for all 7 output files. The preprocessing pipeline (v6) was also re-run on September 20, 2026, before registration, and all 9 of its output files were identical. There were no differences in the 30-minute IS/IV values between v5 and v6. IS/IV and the primary estimates were independently recalculated with separate code, with differences limited to the level of rounding. The SHA-256 hash of the copy of SAP_v1.0.pdf on OSF matches that of the frozen file.

### 2.8 Deviations from the registered analysis plan

The date range given in the OSF registration was corrected from 2003–2005 to May 2002– February 2006; this was a factual correction that did not alter the analysis plan. The SAP stated that the secondary data analysis template would be used, but the registration was filed using the OSF Preregistration template; this was clarified in an OSF update. The statement in Section 4 of the SAP that the 60-minute IS/IV comparisons had not been seen was corrected in the OSF registration. All changes were made on September 29, 2026, using the OSF update feature, and each included a rationale. There were no deviations from the analysis plan, and the analysis script was verified against the SAP. Descriptive statistics outlined in SAP Table 2 are provided in Supplementary Table S2.

**Table 2.** Summary of Secondary Actigraphic Measures: Descriptive Statistics and Group Comparisons

| **Measure** | **n (B/U)** | **Bipolar** | **Unipolar** | **Difference [95% CI]** | **Hedges’ g [95% CI]** | **Cliff’s δ [95% CI]** |
|---|---|---|---|---|---|---|
| **Linear measures** |  | *Mean ± SD* | *Mean ± SD* | *Welch Δ* |  |  |
| IS (60-min bins) | 8 / 14 | 0.397 ± 0.095 | 0.441 ± 0.131 | −0.044 [−0.146, 0.058] | −0.35 [−1.19, 0.50] | −0.25 [−0.63, 0.22] |
| IV (60-min bins) | 8 / 14 | 0.825 ± 0.283 | 0.802 ± 0.277 | 0.023 [−0.243, 0.290] | 0.08 [−0.76, 0.92] | 0.13 [−0.38, 0.57] |
| M10 (counts/min) | 8 / 15 | 317.0 ± 192.0 | 349.8 ± 140.6 | −32.8 [−202.0, 136.3] | −0.20 [−1.03, 0.63] | −0.18 [−0.61, 0.33] |
| L5 (counts/min) | 8 / 15 | 13.8 ± 5.7 | 9.7 ± 5.1 | 4.2 [−1.0, 9.4] | 0.75 [−0.11, 1.60] | 0.38 [−0.12, 0.73] |
| L5 onset R | 8 / 15 | 0.914 ± 0.056 | 0.879 ± 0.076 | 0.034 [−0.024, 0.093] | 0.47 [−0.37, 1.31] | 0.27 [−0.21, 0.64] |
| M10 onset R | 8 / 15 | 0.841 ± 0.114 | 0.896 ± 0.078 | −0.055 [−0.154, 0.045] | −0.57 [−1.41, 0.28] | −0.28 [−0.67, 0.22] |
| **Circular measures** |  | *Circular mean* | *Circular mean* | *Difference (h)* |  |  |
| L5 onset | 8 / 15 | 01:55 | 01:59 | −0.06 [−2.91, 2.68] | — | — |
| M10 onset | 8 / 15 | 10:03 | 10:51 | −0.80 [−3.76, 1.19] | — | — |

*Note:* B/U = Bipolar/Unipolar; IS = interdaily stability; IV = intradaily variability; M10 = mean activity of the most active 10 consecutive hours; L5 = mean activity of the least active 5 consecutive hours; R = mean resultant length of daily onset times (0–1; day-to-day consistency within each participant). For IS and IV, the unipolar sample size was reduced (*n* = 14) because one unipolar participant had fewer than 12 valid days, the minimum required for these measures (Section 2.5). For linear measures, group values are presented as mean ± standard deviation (SD) and group differences as Welch’s mean difference (Welch Δ). For circular measures (L5 onset and M10 onset), group values are presented as circular means (clock time), and differences are calculated in hours (h) with approximate 95% confidence intervals (CI). The fallback method (percentile bootstrap with 10,000 resamples) was applied for circular CIs because the maximum individual deviation from the common circular mean exceeded 6 hours. Hedges' *g* and Cliff's *δ* are not applicable ("—") for circular measures. All differences are calculated as Bipolar minus Unipolar.

### 2.9 Data, code and AI-use statements

The code was written and the derived tables were generated using data from the open-access Depresjon dataset (Zenodo; DOI 10.5281/zenodo.1219550). The analysis code (MIT License) and the processed participant-level tables, results and figures (CC BY-NC 4.0 license) are publicly available on OSF at https://doi.org/10.17605/OSF.IO/BPC8N.

#### Use of AI tools

Between September and December 2026, Claude (Anthropic) was employed via Claude Code and the Claude desktop application across multiple stages of the work. Its tasks included drafting the statistical analysis plan and the OSF registration document; developing the preprocessing (v6), analysis, and figure scripts; creating an independent verification script and auditing the analysis script for compliance with the analysis plan; conducting literature searches and checking bibliographic details against their corresponding DOIs; assembling the reference list; generating table data from the analysis outputs; and producing the README and licence files for the OSF repository. Although the author wrote the manuscript text, Claude performed language editing, verified reported numerical values and statements against the analysis outputs and cited sources, identified inconsistencies while proposing revisions, and applied formatting fixes upon the author’s request. Initial drafts of Sections 2.1 and 2.2, along with the ethics statement in Section 2.3, were composed by Claude and subsequently revised or approved by the author. Every methodological decision—comprising the designation of the primary outcome (RA) and the exploratory measures, the non-wear criteria, and the estimation and interpretation frameworks—was taken by the author, who likewise approved the final analysis plan.

For validation purposes, IS and IV values were independently recomputed directly from the raw data using a standalone script written and executed by Claude. Circumventing the preprocessing pipeline, this script relied solely on the list of valid days extracted by that pipeline. Separately, a second automated routine embedded within the main analysis script verified the primary estimates through an alternative computational pathway. Both checks corroborated the original findings, exhibiting discrepancies confined strictly to floating-point rounding (at most 4.4 × 10⁻¹⁶ for IS/IV and 4.7 × 10⁻¹⁵ for the primary estimates). Moreover, on 1 October 2026, the author executed the unaltered analysis script within a separate directory, yielding seven output files that were byte-for-byte identical to the originals. All outputs were inspected by the author, who accepts complete responsibility for the content of this manuscript.

## 3. Results

### 3.1 Participants and data

All 55 participants (8 bipolar, 15 unipolar, and 32 controls) were included in the analysis (Table 1), accounting for 1,144 raw calendar days across the sample (detailed in Supplementary Table S1). Data filtering yielded 1,029 complete days, 723 valid days (wear time ≥ 20 h/day), and 653 days eligible for RA, M10, and L5 analyses. Complete-day exclusion due to insufficient wear was higher in controls (37.8%) than in bipolar (14.3%) and unipolar (15.0%) groups. Adding the second exclusion criterion to the first (Section 2.4) removed 42 additional complete days (bipolar: 8, 6.3%; unipolar: 3, 1.3%; controls: 31, 4.6%). The IS and IV analyses included 52 participants with ≥12 valid days; three individuals did not meet this requirement and were excluded from the IS and IV analyses only (condition_8: unipolar, 9 days; control_1 and control_10: controls, 10 days each). Onsets could not be determined for 49 L5 days (bipolar: 5; unipolar: 12; controls: 32; 7.5% of the 653 eligible days) and 10 M10 days (bipolar: 3; unipolar: 2; controls: 5; 1.5%), all attributable to condition (1) in Section 2.5; no participants were excluded for having <5 determinable onset days.

### 3.2 Primary outcome: relative amplitude

The relative amplitude (RA) was 0.887 ± 0.078 (mean ± SD) for the bipolar group and 0.940 ± 0.024 for the unipolar group, with the control group (0.947 ± 0.030; Supplementary Table S2) provided strictly as a reference rather than for direct statistical comparison. The Welch mean difference (bipolar − unipolar) between the groups was −0.053 (95% CI [−0.118, 0.012], p = 0.096); because this confidence interval includes zero, the Welch-based result is inconclusive. Conversely, the non-parametric Cliff’s δ was −0.62 (95% CI [−0.87, −0.12]), which excludes zero and is consistent with lower RA in the bipolar group. Because these two estimators diverged, the primary finding was labelled “not robust (sensitive to outliers)”, as prespecified.

Effect size magnitude, evaluated using Hedges’ g, was −1.05 (95% CI [−1.93, −0.16]), indicating a difference ranging from large to negligible in the direction of lower RA in the bipolar group (Figure 1). This interval was used only to assess magnitude. Regarding the interpretation protocol, the SAP did not specify to which estimator’s confidence interval the rule for classifying results as “consistent with” or “inconclusive” (Section 2.6) should apply; consequently, the analysis script applied the rule to the Welch and Cliff confidence intervals independently, a methodological decision established before the results were generated. Finally, the bipolar group included one outlying value (case condition_18, RA = 0.704), whereas the next lowest value in the bipolar group was 0.889 (Figure 2).

**Figure 1.**
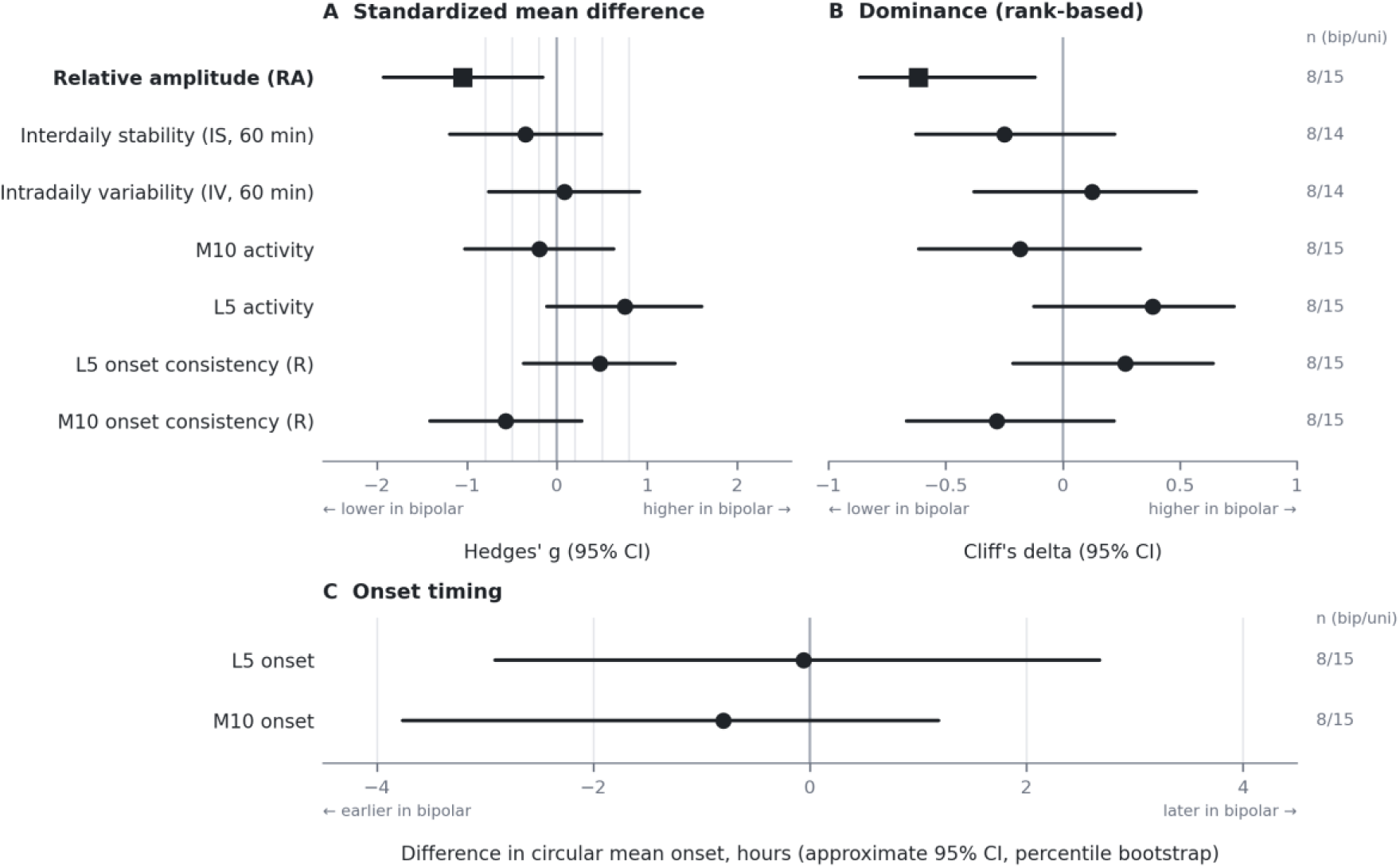
Estimates of differences between the bipolar and unipolar groups for the primary and exploratory actigraphic measures. **(A)** Standardized mean differences evaluated using Hedges’ *g*, with 95% confidence intervals (CIs) derived from noncentral *t*-distributions. **(B)** Rank-based dominance evaluated using Cliff’s *δ* and its corresponding 95% CI. **(C)** Differences in group circular mean onset times for L5 and M10, reported in hours. Because the largest individual deviation from the common circular mean exceeded 6 hours, approximate 95% CIs were calculated using the fallback method via percentile bootstrap with 10,000 resamples (Section 2.6). The square marker denotes the primary measure (RA), whereas circle markers denote exploratory measures. Horizontal lines represent the 95% CIs, and the solid vertical line at zero indicates no group difference. In Panel A, light gray vertical lines denote Cohen’s magnitude thresholds (±0.2, ±0.5, and ±0.8). The rightmost column displays the sample sizes (*n*) for the bipolar and unipolar groups, respectively. All differences are calculated as Bipolar minus Unipolar; thus, negative values indicate lower values in the bipolar group (Panels A and B) or earlier onset times (Panel C). For IS and IV, estimates were computed using 60-minute bins and restricted to the first 12 valid days of recording, resulting in a reduced unipolar sample size (*n* = 14). *Abbreviations:* RA = relative amplitude; IS = interdaily stability; IV = intradaily variability; M10 = mean activity of the most active 10 consecutive hours; L5 = mean activity of the least active 5 consecutive hours; R = mean resultant length of daily onset times (intra-individual day-to-day consistency).

**Figure 2.**
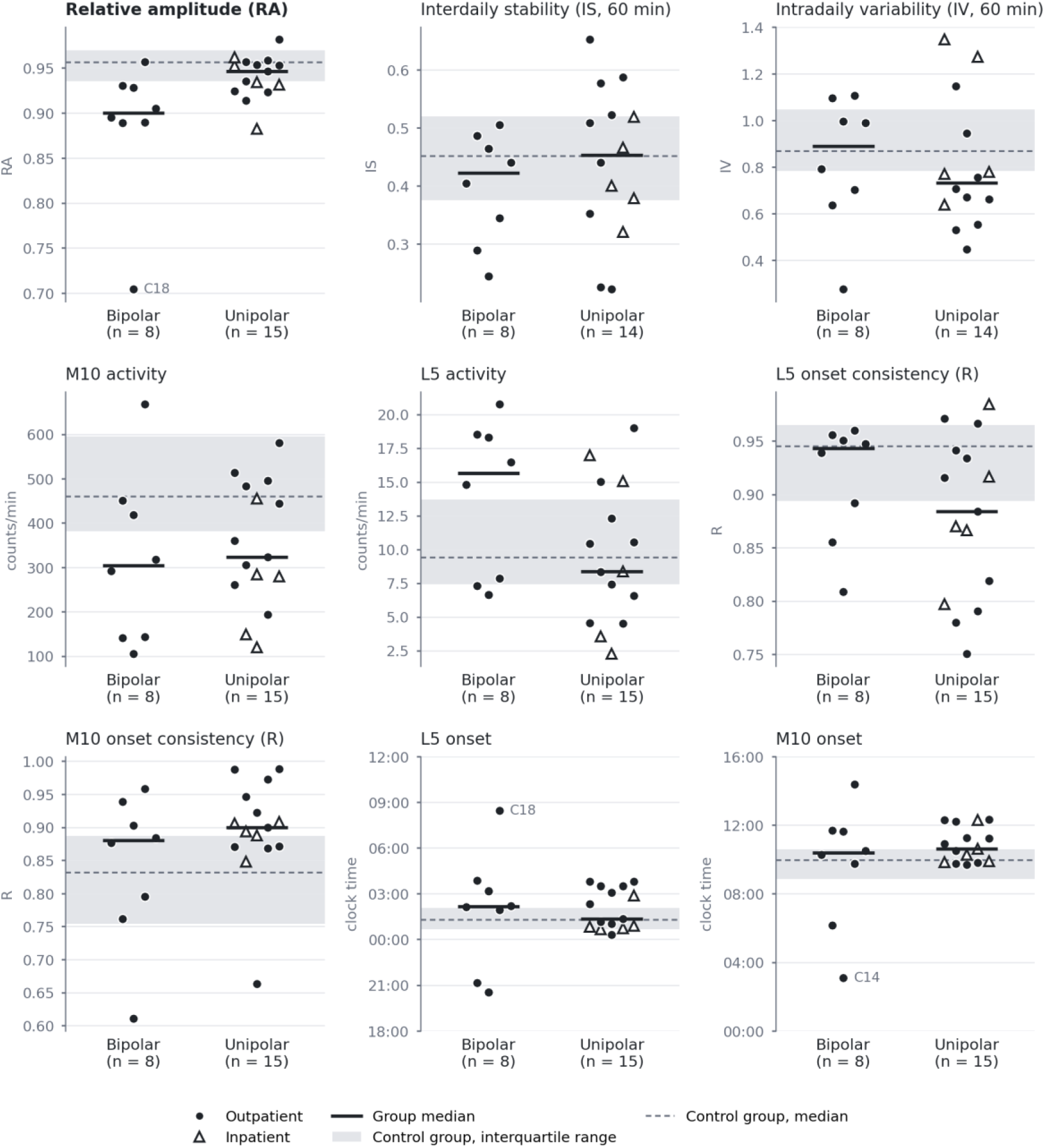
Participant-level distribution of primary and exploratory actigraphic measures for the bipolar and unipolar groups, with the control group provided as a reference. Each of the nine panels corresponds to a distinct actigraphic measure. Each marker represents one participant’s value; solid circles denote outpatients, whereas open triangles denote inpatients. The short, solid black horizontal lines indicate the group medians. The light gray shaded band represents the interquartile range (Q1–Q3) of the control group, and the dashed gray line represents the control median (*n* = 32; for IS and IV, *n* = 30). The horizontal spread (jitter) of the data points is strictly for visibility and to prevent overplotting. Note that IS and IV were computed using only the first 12 valid days, while all other measures utilized all available valid days. In the onset panels, individual data points represent intra-individual circular means. To prevent splitting the distribution of times crossing midnight, the y-axis for L5 onset extends from 18:00 to 12:00 the following day. The median lines in the onset panels are strictly descriptive and are not the group circular means reported in Table 2. C18 and C14 mark condition_18 and condition_14, the participants with the largest deviations discussed in Sections 3.2 and 3.3. *Abbreviations:* RA = relative amplitude; IS = interdaily stability; IV = intradaily variability; M10 = mean activity of the most active 10 consecutive hours; L5 = mean activity of the least active 5 consecutive hours; R = mean resultant length of daily onset times (intra-individual day-to-day consistency).

### 3.3 Exploratory outcomes

Analysis of the eight exploratory actigraphic measures (IS, IV, M10, L5, L5 onset R, M10 onset R, L5 onset, and M10 onset) yielded inconclusive results, as all respective confidence intervals included zero (Table 2; Figure 1). The parametric Welch and non-parametric Cliff’s δ estimators were concordant for all six linear measures. Furthermore, effect size estimates (Hedges’ *g*) revealed wide confidence intervals for these linear measures; in all six cases, the interval encompassed a large effect in at least one direction, and for five of the six, it extended to at least a small effect in the opposite direction. For the two circular measures (L5 onset and M10 onset), the fallback method was applied to calculate approximate confidence intervals because the largest deviation from the common circular mean exceeded 6 hours for both measures (6.47 hours for case condition_18 in L5 onset, and 7.54 hours for case condition_14 in M10 onset). Finally, as prespecified (Section 2.6), these exploratory findings do not supersede the primary finding. Comprehensive descriptive statistics for all measures, including the control group, are provided in Supplementary Table S2.

### 3.4 Sensitivity analyses

The results of the four prespecified sensitivity analyses (S1–S4; Section 2.6) are detailed in Supplementary Table S3 and Supplementary Figure S1. In S1, the exclusion of inpatients reduced the unipolar group from 15 to 10 participants (and from 14 to 9 for the IS and IV measures) since all five inpatients belonged to this group; the bipolar sample size was unchanged. For RA, the S1 outcomes mirrored the primary analysis: the Welch mean difference was −0.057 (95% CI [−0.123, 0.008]), while Cliff’s δ was −0.68 (95% CI [−0.90, −0.16]) and Hedges’ g was −1.02 (95% CI [−1.96, −0.05]). Because no S1 point estimate changed direction or decreased in magnitude by more than 50% compared to the primary analysis, the predefined criteria for further discussing inpatient status were not fulfilled. In S2, using 30-minute bins to compute IS and IV resulted in differences of −0.041 (95% CI [−0.128, 0.046]) and 0.035 (95% CI [−0.249, 0.319]), respectively. The “scale-dependent” designation was omitted since the IV estimates derived from both 30-minute and 60-minute bins aligned in direction. For S3, recalculating IS and IV using all available valid days (n = 8/15) produced differences of −0.046 (95% CI [−0.160, 0.068]) and 0.007 (95% CI [−0.254, 0.267]). In S4, deriving RA strictly from the first 12 valid days (n = 8/14) showed the same divergence: an inconclusive Welch difference (−0.053, 95% CI [−0.120, 0.015]) alongside a Cliff’s δ that excluded zero (−0.57, 95% CI [−0.84, −0.07]). Ultimately, none of the sensitivity analyses altered the interpretation of either the primary or exploratory findings.

## 4. Discussion

This exploratory study estimated differences in circadian rest–activity rhythms between adults experiencing bipolar and unipolar depressive episodes. While the eight exploratory actigraphic measures yielded inconclusive results, the primary measure, relative amplitude (RA), yielded divergent results depending on the estimator. The Welch mean difference for RA was inconclusive, likely because the sample was small and the mean and standard deviation are highly sensitive to extreme values. Specifically, a single outlier in the bipolar group inflated the group’s variance, thereby widening the confidence interval. In contrast, when evaluated using Cliff’s delta—a rank-based metric robust to outliers—the data were consistent with a lower RA in the bipolar group. Because the two estimators diverged, this primary finding was labelled “not robust (sensitive to outliers)”, a label that reflects the dependence of the result on the choice of estimator. Furthermore, while the point estimate for Hedges’ g suggested a large effect, its confidence interval ranged from a large to a negligible effect, reflecting the small sample. This overall pattern—an inconclusive Welch estimate alongside a Cliff’s delta excluding zero— remained consistent across sensitivity analyses that excluded inpatients (S1) and restricted RA to the first 12 valid days (S4). Taken together, these findings may indicate a reduced day–night rest–activity contrast in bipolar depression, although the sensitivity of the data to a single outlier necessitates cautious interpretation.

Berle et al. (2010), who collected and first analysed these data, primarily focused on contrasting schizophrenia with major depression. They briefly noted no differences between the unipolar and bipolar subgroups but reported no numerical results. Our inconclusive Welch result is compatible with their brief statement, whereas Cliff’s δ was consistent with lower RA in the bipolar group, a rank-based estimate they did not report; because the two estimators diverged, this finding was labelled “not robust (sensitive to outliers)”. Direct numerical comparisons between the two studies are precluded by several methodological distinctions. For instance, Berle et al. computed RA from an averaged 24-hour profile, whereas we computed it for each day and averaged the daily values; the two approaches are not numerically interchangeable. They also did not report separate M10 or L5 values. Furthermore, they computed IS and IV over the whole recording period without reporting the bin width or a non-wear rule. In contrast, we applied prespecified non-wear rules, standardized IS and IV to the first 12 valid days using 60-minute bins, and conducted our analyses under an analysis plan registered before the analyses were run.

Leseur et al. (2026) reported lower L5 and M10 values in the bipolar group compared to the unipolar group in a larger sample of 42 bipolar and 93 unipolar patients. In our study, the point estimate for M10 points in the same direction, although the estimate is small and inconclusive. For L5, our point estimate lies in the opposite direction; however, our wide confidence interval does not exclude their finding of a lower L5 in the bipolar group. This divergence most likely reflects our markedly smaller sample size (8 bipolar and 15 unipolar patients), which limits the precision of our estimates. Furthermore, underlying differences in sample characteristics, medication profiles, and potential variations in actigraphic preprocessing methods may also contribute to these discrepancies.

A meta-analysis of 34 studies by Wüthrich et al. (2022) found that actigraphy-measured overall activity was reduced compared to controls in both unipolar (SMD −0.82) and bipolar depression (SMD −0.94), with overlapping confidence intervals. The similarity in overall activity reduction aligns with our small and inconclusive estimate for M10, our measure of daytime activity. This suggests that measures capturing the 24-hour distribution of rest and activity, such as RA, may be more informative when comparing the two groups. In a large population-based sample of 91,105 UK Biobank participants evaluated with wrist-worn accelerometry, lower RA (per quintile decrease) was associated with both lifetime major depression (OR 1.06) and lifetime bipolar disorder (OR 1.11), with the association appearing numerically stronger for bipolar disorder (Lyall et al., 2018). This pattern is compatible with the direction of our Cliff’s δ estimate, although Lyall et al. (2018) compared each condition with participants without that diagnosis rather than directly contrasting the two clinical groups. Furthermore, their participants were assessed for lifetime diagnoses rather than active depressive episodes, and their RA values are not numerically comparable to ours because they were derived from accelerometer data rather than activity counts.

Turning to the eight exploratory measures, all comparisons yielded inconclusive results. Crucially, the wide confidence intervals reflect a lack of statistical precision rather than evidence of equivalence or “no difference” between the unipolar and bipolar groups. Despite this uncertainty, the point estimates for L5 and M10 provide a hypothesis-generating observation regarding the lower RA in the bipolar sample. The predefined statistical analysis plan hypothesized that a lower RA would primarily be driven by diminished daytime activity (lower M10). In contrast, the observed pattern suggests that the reduced rest–activity contrast might be driven more by elevated nighttime activity (higher L5) than by lower daytime activity. However, this is an exploratory observation that requires confirmation in larger samples. Finally, estimates for timing (L5 and M10 onset) and for rhythm stability, fragmentation, and day-to-day consistency (IS, IV, and R) were similarly inconclusive. In comparison, Robillard et al. (2013) reported a delayed melatonin onset in adolescents and young adults with bipolar disorder. Melatonin secretion is closely related to sleep onset, making it most analogous to our L5 onset measure. Our point estimate for L5 onset showed almost no difference (−0.06 hours), but its wide confidence interval does not exclude a delay. It is also important to note that melatonin secretion and motor activity are distinct markers assessed in different populations. In a sample of inpatients across various mood episodes, Krane-Gartiser et al. (2017) found no differences in overall 24-hour activity—a finding compatible with our inconclusive M10 estimate—but reported greater morning-to-evening variation in unipolar patients compared to bipolar groups. However, our wide intervals preclude any definitive comparisons with their findings regarding activity timing.

Several methodological and clinical strengths bolster this study. Foremost is our adherence to open science practices and transparency: the statistical analysis plan was registered before the registered analyses were run, and the author’s prior partial knowledge of group-comparison results was disclosed (Section 2.1). Furthermore, the analysis code and derived tables will be shared on OSF, and the dataset itself is publicly available. Analytically, we adopted an estimation-focused approach. By reporting Welch’s mean differences, Hedges’ g, and the outlier-robust Cliff’s δ together, we provided a transparent evaluation of effect sizes and data distribution rather than relying on dichotomous significance testing. Additionally, all 55 participants in the dataset were included, and days were selected using prespecified wear-time rules rather than case-by-case decisions. Clinically, the two groups had similar baseline depression severity (mean MADRS scores of 22.5 and 22.9), reducing the likelihood that any group differences reflected differing degrees of depression. Finally, although all five inpatients belonged to the unipolar group, the pattern for RA was unchanged when inpatients were excluded (S1), suggesting that it was not explained by inpatient status.

Several limitations must be considered. First, the markedly small sample size (8 bipolar and 15 unipolar patients) severely constrained statistical precision. A post hoc sensitivity calculation indicated that with 80% power at a two-tailed α = 0.05, this sample could only reliably detect very large effects (d ≈ 1.29), consistent with the wide confidence intervals across our estimates. Consequently, the RA result was fragile and highly sensitive to a single outlier (condition_18); in an analysis that was not prespecified, excluding this participant increased the bipolar group’s mean RA to 0.913, compared to the unipolar mean of 0.940. Clinically, the bipolar sample consisted almost entirely of patients with bipolar II disorder (n = 7), precluding subtype-specific analyses and limiting generalizability to bipolar I disorder. Furthermore, medication data were not available at the individual level; Berle et al. (2010) reported only that 15 of the 23 patients used antidepressants and 8 used no psychotropic medication. Because psychotropic agents can affect motor activity and circadian rhythms (Hennion et al., 2024; Moon et al., 2021; Xu et al., 2025), their effects remain an unmeasured confounder. Additionally, participant age was available only in five-year bands, and in accordance with the predefined statistical analysis plan, no covariate adjustments were performed. The cross-sectional design also prevents distinguishing whether the actigraphic differences are episode-dependent states or persistent traits.

Methodologically, the prespecified non-wear rules developed for this study—particularly Rule 2—lack external validation. While these rules led to a high exclusion rate of full days in the reference control group (37.8%)—limiting the interpretation of reference values—the rates were lower and comparable between the bipolar (14.3%) and unipolar (15.0%) groups, making differential day exclusion an unlikely explanation for the main comparison. Moreover, the data were collected between 2002 and 2006 using a single device model (Actiwatch AW4); these legacy activity counts are not directly interchangeable with modern raw accelerometry. Finally, as previously disclosed, the author’s prior partial knowledge of group-comparison results means that this study should be regarded as exploratory, and confirmatory testing in independent samples is needed.

## 5. Conclusion

In conclusion, this small study, conducted under a registered analysis plan, provides a fragile signal that relative amplitude (RA) may be lower in bipolar depression compared to unipolar depression, a finding that depended on the choice of estimator. Additionally, the exploratory observation that this reduced rest–activity contrast might be driven more by elevated nighttime activity (L5) than by reduced daytime activity (M10) provides a hypothesis-generating insight about rest–activity patterns in bipolar depression. Future confirmatory research should employ larger samples and longitudinal designs, while incorporating individual-level medication records and separately analyzing bipolar subtypes. To facilitate these next steps, the effect size estimates from our analyses can inform sample size and power calculations in subsequent investigations.

## Data Availability

All data referred to in the manuscript are publicly available. Source data (Depresjon dataset): https://doi.org/10.5281/zenodo.1219550. Code, derived tables, results and figures: https://doi.org/10.17605/OSF.IO/BPC8N.

## Declarations

### Ethics statement

See Section 2.3.

### Data and code availability

Source data: https://doi.org/10.5281/zenodo.1219550. Code, derived tables, results and figures: https://doi.org/10.17605/OSF.IO/BPC8N. Registered analysis plan: https://doi.org/10.17605/OSF.IO/ZQPD9.

### Author contributions

E.Y. conceived the study, wrote the analysis plan, conducted the analyses, and wrote the manuscript.

## Acknowledgements

The author thanks the creators of the Depresjon dataset for making their data openly available.

## Use of AI tools

See Section 2.9.

## Supplementary material

**Supplementary Table S1.** Day-level data flow by group.

| Step | Total | Bipolar | Unipolar | Controls |
|---|---|---|---|---|
| Initial sample size (N) | 55 | 8 | 15 | 32 |
| Raw calendar days | 1,144 | 142 | 263 | 739 |
| (−) Partial days | 115 (10.1%) | 16 (11.3%) | 30 (11.4%) | 69 (9.3%) |
| = Complete days | 1,029 | 126 | 233 | 670 |
| (−) Wear time < 20 h | 306 (29.7%) | 18 (14.3%) | 35 (15.0%) | 253 (37.8%) |
| Rule 1 alone | 264 (25.7%) | 10 (7.9%) | 32 (13.7%) | 222 (33.1%) |
| Incremental contribution of Rule 2 | 42 (4.1%) | 8 (6.3%) | 3 (1.3%) | 31 (4.6%) |
| = Valid days | 723 | 108 | 198 | 417 |
| (−) No valid day d+1 for M10/L5 | 70 (9.7%) | 8 (7.4%) | 20 (10.1%) | 42 (10.1%) |
| = M10/L5/RA days | 653 | 100 | 178 | 375 |
| Participants analyzed (≥ 1 M10/L5 day) | 55 | 8 | 15 | 32 |
| Participants analyzed for IS/IV (≥ 12 valid days) | 52 | 8 | 14 | 30 |

Note: Percentages for each exclusion step indicated by “(−)” were calculated relative to the count of the immediately preceding total step indicated by “=” (with partial days calculated relative to raw calendar days). Percentages for the subcategories “Rule 1 alone” and “Incremental contribution of Rule 2” were both computed relative to complete days (e.g., 264 / 1,029 = 25.7%). Non-wear detection rules correspond to criteria (1) and (2) detailed in Section 2.4 (Rule 1: low-variance window; Rule 2: repeated non-zero value). “Incremental contribution of Rule 2” denotes complete days that would have been retained under Rule 1 alone but were excluded specifically upon the addition of Rule 2. In the primary analysis, interdaily stability (IS) and intradaily variability (IV) were computed from each participant’s first 12 valid days, yielding an evaluable sample of 52 participants (8 bipolar, 14 unipolar, and 30 controls; three participants with fewer than 12 valid days were excluded from these two measures only). For IS and IV, the full set of 723 valid days was used only in sensitivity analysis S3 (Section 2.6).

**Supplementary Table S2.** Descriptive Statistics for Primary and Exploratory Actigraphic Measures Across All Groups.

| **Variable & Statistic** | **Bipolar (n = 8)** | **Unipolar (n = 15)** | **Controls (n = 32)** |
|---|---|---|---|
| **RA** |  |  |  |
| Mean ± SD | 0.887 ± 0.078 | 0.940 ± 0.024 | 0.947 ± 0.030 |
| Median [IQR] | 0.900 [0.890, 0.928] | 0.946 [0.928, 0.955] | 0.956 [0.935, 0.969] |
| **IS (60-min bins) \*** |  |  |  |
| Mean ± SD | 0.397 ± 0.095 | 0.441 ± 0.131 | 0.442 ± 0.113 |
| Median [IQR] | 0.422 [0.331, 0.469] | 0.453 [0.359, 0.521] | 0.451 [0.375, 0.519] |
| **IV (60-min bins) \*** |  |  |  |
| Mean ± SD | 0.825 ± 0.283 | 0.802 ± 0.277 | 0.906 ± 0.183 |
| Median [IQR] | 0.891 [0.687, 1.022] | 0.732 [0.645, 0.903] | 0.869 [0.784, 1.049] |
| **M10 (counts/min)** |  |  |  |
| Mean ± SD | 317.0 ± 192.0 | 349.8 ± 140.6 | 478.6 ± 126.7 |
| Median [IQR] | 304.6 [142.5, 426.5] | 323.2 [270.1, 469.1] | 459.2 [381.9, 595.5] |
| **L5 (counts/min)** |  |  |  |
| Mean ± SD | 13.8 ± 5.7 | 9.7 ± 5.1 | 12.2 ± 7.3 |
| Median [IQR] | 15.6 [7.7, 18.4] | 8.4 [5.6, 13.7] | 9.4 [7.4, 13.7] |
| **L5 onset R** |  |  |  |
| Mean ± SD | 0.914 ± 0.056 | 0.879 ± 0.076 | 0.919 ± 0.076 |
| Median [IQR] | 0.943 [0.883, 0.952] | 0.884 [0.808, 0.938] | 0.945 [0.894, 0.965] |
| **M10 onset R** |  |  |  |
| Mean ± SD | 0.841 ± 0.114 | 0.896 ± 0.078 | 0.801 ± 0.140 |
| Median [IQR] | 0.880 [0.787, 0.912] | 0.900 [0.871, 0.934] | 0.832 [0.754, 0.887] |
| **L5 onset** |  |  |  |
| Circular mean | 01:55 | 01:59 | 01:26 |
| Group R | 0.645 | 0.946 | 0.948 |
| **M10 onset** |  |  |  |
| Circular mean | 10:03 | 10:51 | 09:53 |
| Group R | 0.689 | 0.967 | 0.948 |

*Note.* RA = relative amplitude; IS = interdaily stability; IV = intradaily variability; M10 = mean activity of the most active 10 consecutive hours; L5 = mean activity of the least active 5 consecutive hours. For linear measures, data are presented as mean ± standard deviation (SD) and median with interquartile range [IQR], where IQR denotes the first and third quartiles [Q1, Q3]. For circular measures (L5 onset and M10 onset), values are presented as the circular mean (clock time) and the group *R*. Two *R* measures are reported: "onset *R*" refers to the intra-individual day-to-day consistency of onset times (mean resultant length), whereas "group *R*" is a distinct measure indicating the concentration of the participants' average onset times within each group (where 1 indicates all participants share the exact same mean onset time).

For IS and IV, sample sizes were reduced (Bipolar *n* = 8; Unipolar *n* = 14; Controls *n* = 30) because the prespecified protocol required using only the first 12 valid days of recording (Section 2.5); participants with fewer than 12 valid days were excluded from these specific measures. The control group is included strictly as a descriptive reference and no formal hypothesis testing was conducted between the clinical groups and controls.

**Supplementary Table S3.** Results of Prespecified Sensitivity Analyses on Primary and Exploratory Actigraphic Measures.

| **Measure & Sensitivity Analysis** | **n (B/U)** | **Bipolar** | **Unipolar** | **Welch Δ [95% CI]** | **Hedges’ g [95% CI]** | **Cliff’s δ [95% CI]** |
|---|---|---|---|---|---|---|
| **Relative amplitude (RA)** |  | *Mean ± SD* | *Mean ± SD* |  |  |  |
| S1: Inpatients excluded | 8 / 10 | 0.887 ± 0.078 | 0.945 ± 0.020 | −0.057 [−0.123, 0.008] | −1.02 [−1.96, −0.05] | −0.68 [−0.90, −0.16] |
| S4: First 12 valid days | 8 / 14 | 0.885 ± 0.080 | 0.938 ± 0.026 | −0.053 [−0.120, 0.015] | −0.98 [−1.85, −0.08] | −0.57 [−0.84, −0.07] |
| **Interdaily stability (IS)** |  |  |  |  |  |  |
| S1: Inpatients excluded (60-min bins) | 8 / 9 | 0.397 ± 0.095 | 0.454 ± 0.156 | −0.057 [−0.191, 0.077] | −0.41 [−1.32, 0.51] | −0.33 [−0.74, 0.26] |
| S2: 30-min bins | 8 / 14 | 0.337 ± 0.077 | 0.378 ± 0.117 | −0.041 [−0.128, 0.046] | −0.37 [−1.21, 0.47] | −0.23 [−0.61, 0.24] |
| S3: All valid days (60-min bins) | 8 / 15 | 0.390 ± 0.121 | 0.436 ± 0.124 | −0.046 [−0.160, 0.068] | −0.36 [−1.19, 0.48] | −0.15 [−0.56, 0.32] |
| **Intradaily variability (IV)** |  |  |  |  |  |  |
| S1: Inpatients excluded (60-min bins) | 8 / 9 | 0.825 ± 0.283 | 0.713 ± 0.218 | 0.112 [−0.155, 0.379] | 0.42 [−0.50, 1.33] | 0.31 [−0.27, 0.72] |
| S2: 30-min bins | 8 / 14 | 0.821 ± 0.312 | 0.786 ± 0.268 | 0.035 [−0.249, 0.319] | 0.12 [−0.72, 0.95] | 0.14 [−0.37, 0.59] |
| S3: All valid days (60-min bins) | 8 / 15 | 0.822 ± 0.286 | 0.815 ± 0.255 | 0.007 [−0.254, 0.267] | 0.02 [−0.80, 0.85] | 0.10 [−0.40, 0.55] |
| **M10 (counts/min)** |  |  |  |  |  |  |
| S1: Inpatients excluded | 8 / 10 | 317.0 ± 192.0 | 395.9 ± 125.5 | −79.0 [−251.0, 93.0] | −0.48 [−1.37, 0.43] | −0.35 [−0.74, 0.22] |
| **L5 (counts/min)** |  |  |  |  |  |  |
| S1: Inpatients excluded | 8 / 10 | 13.8 ± 5.7 | 9.9 ± 4.6 | 4.0 [−1.4, 9.3] | 0.74 [−0.19, 1.65] | 0.38 [−0.18, 0.75] |
| **L5 onset R** |  |  |  |  |  |  |
| S1: Inpatients excluded | 8 / 10 | 0.914 ± 0.056 | 0.875 ± 0.083 | 0.038 [−0.031, 0.108] | 0.50 [−0.41, 1.40] | 0.28 [−0.26, 0.68] |
| **M10 onset R** |  |  |  |  |  |  |
| S1: Inpatients excluded | 8 / 10 | 0.841 ± 0.114 | 0.899 ± 0.095 | −0.058 [−0.166, 0.050] | −0.53 [−1.43, 0.38] | −0.30 [−0.69, 0.23] |
| **Circular measures (onset times)** |  | *Circular mean* | *Circular mean* | *Difference (h) [approx. 95% CI]* |  |  |
| L5 onset (S1: Inpatients excluded) | 8 / 10 | 01:55 | 02:23 | −0.47 [−3.39, 2.33] | — | — |
| M10 onset (S1: Inpatients excluded) | 8 / 10 | 10:03 | 10:59 | −0.95 [−3.97, 1.10] | — | — |

*Note.* B/U = Bipolar/Unipolar; RA = relative amplitude; IS = interdaily stability; IV = intradaily variability; M10 = mean activity of the most active 10 consecutive hours; L5 = mean activity of the least active 5 consecutive hours; R = mean resultant length of daily onset times (0–1; day-to-day consistency within each participant).

Analyses S1–S4 correspond to the four prespecified sensitivity protocols detailed in Section 2.6: S1 excludes inpatients; S2 computes IS and IV using 30-minute bins instead of 60-minute bins; S3 computes IS and IV using all available valid days rather than restricting to the first 12; and S4 calculates RA strictly from the first 12 valid days. Estimates from the primary analyses can be found in Table 2.

For S1, the unipolar sample size (*n*) was reduced to 10 because all five inpatients in the sample belonged to the unipolar group. For IS and IV in S1, the unipolar sample size was further reduced to 9 because one unipolar outpatient had fewer than 12 valid days. The bipolar sample size (*n* = 8) remained constant across all analyses.

For linear measures, data are presented as mean ± standard deviation (SD), and group differences as Welch’s mean difference (Welch Δ). For circular measures (L5 onset and M10 onset), values are presented as circular means (clock time), and differences are calculated in hours (h) with approximate 95% confidence intervals (CI) derived via the fallback method (percentile bootstrap with 10,000 resamples). Hedges’ *g* and Cliff’s *δ* are not applicable (”—”) for circular measures. All differences are calculated as Bipolar minus Unipolar.

**Supplementary Figure S1.**
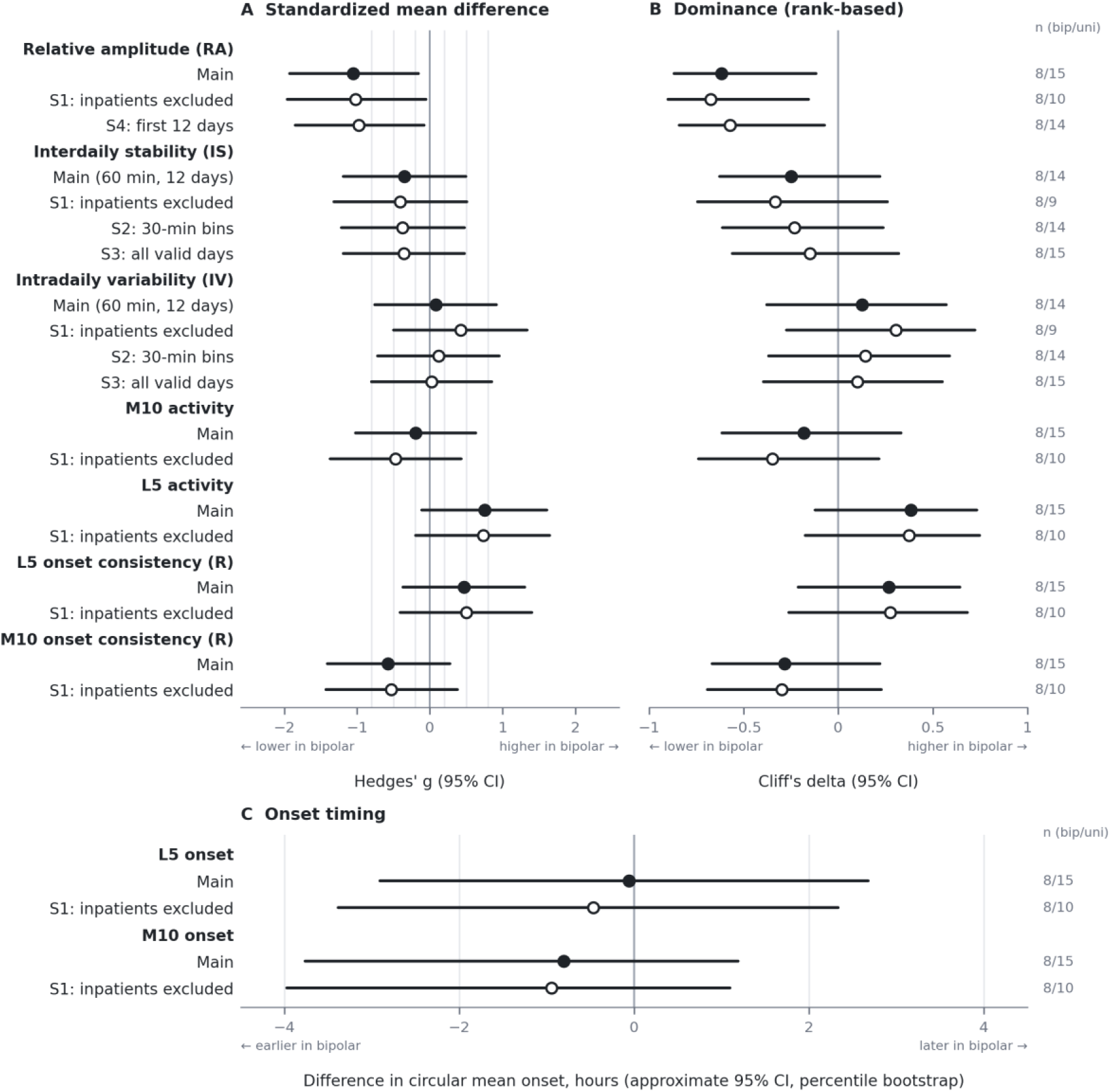
Estimates of differences between the bipolar and unipolar groups across the main analysis and four prespecified sensitivity analyses (S1–S4). **(A)** Standardized mean differences evaluated using Hedges’ *g* with 95% confidence intervals (CIs). **(B)** Rank-based dominance evaluated using Cliff’s *δ* and its corresponding 95% CI. **(C)** Differences in group circular mean onset times for L5 and M10, reported in hours. Each measure begins with a bold heading, followed by the “Main” analysis estimate and the applicable sensitivity analyses. Not all sensitivity analyses apply to all measures (RA includes S1 and S4; IS and IV include S1, S2, and S3; all other measures include only S1). The prespecified sensitivity analyses are defined as follows: S1 excludes inpatients; S2 computes IS and IV using 30-minute bins; S3 computes IS and IV utilizing all valid days; S4 computes RA strictly from the first 12 valid days (for full details, see Section 2.6 and Supplementary Table S3). Solid circles denote the main analysis, whereas open circles represent the sensitivity analyses. Horizontal lines represent the 95% CIs, and the solid vertical line at zero indicates no group difference. In Panel A, light gray vertical lines denote Cohen’s magnitude thresholds (±0.2, ±0.5, and ±0.8). The rightmost column displays the sample sizes (*n*) for the bipolar and unipolar groups, respectively. In S1, the unipolar sample size is reduced to 10 because all five inpatients belonged to the unipolar group (further reduced to 9 for IS and IV due to insufficient valid days). All differences are calculated as Bipolar minus Unipolar; thus, negative values indicate lower values in the bipolar group (Panels A and B) or earlier onset times (Panel C). Because the largest individual deviations from the common circular mean exceeded 6 hours in S1 as well (L5 onset 6.21 h; M10 onset 7.56 h), all approximate 95% CIs in Panel C were calculated using the fallback method.

